# Association of *ITSN1* variants with Parkinson’s disease risk and onset in large-scale biobank data

**DOI:** 10.64898/2026.12.15.26370165

**Authors:** Sheila N. Yeboah, Mariam Isayan, Spencer Grant, Marzieh Khani, Sara Bandres-Ciga, Paul Suhwan Lee, Hampton Leonard, Mary B. Makarious, Global Parkinson’s Genetics Program (GP2)

## Abstract

Rare loss-of-function variants in *ITSN1* have been reported to increase Parkinson’s disease risk in European ancestry, with odds ratios reflecting a 7-fold to 10-fold increase in disease risk. However, this association has not been extensively investigated for common *ITSN1* variants, nor across other genetic ancestries. This study aims to explore the associations of both rare and common genetic variants in *ITSN1* with Parkinson’s disease risk and age at onset across nine diverse ancestries using case-control association and gene-collapsing analyses.

We use multi-ancestry genome-wide genotyping array and whole-genome sequencing data from the Global Parkinson’s Genetics Program (GP2), and additional whole-genome sequencing from the UK Biobank (UKB), and All of Us (AoU), totaling 64,076 cases and 354,293 controls across the three datasets. Variants were annotated and filtered to protein-coding and splicing variants as well as those predicted to be high confidence loss-of-function. We performed a case-control association analysis for *ITSN1* variants with Parkinson’s disease, linear regression of age-at-onset restricted to cases, and gene collapsing models using sequence kernel association test (SKAT) and optimized-SKAT (SKAT-O).

We identified 1,142 *ITSN1* coding and splicing variants across nine ancestral groups, including 40 novel LoF variants, and 52 previously reported variants. In the case-control analysis, four novel missense variants passed Bonferroni correction for significant association with disease. No *ITSN1* variants were found to be significantly associated with age of disease onset in Parkinson’s disease carriers compared to non-carriers. SKAT results suggest coding *ITSN1* variant burden in Middle Eastern (MDE), Ashkenazi Jewish (AJ), and Latino and Indigenous Americas (AMR) populations, and loss-of-function *ITSN1* variant burden in European populations is associated with Parkinson’s disease risk. However, these results did not replicate across the same ancestries within different datasets.

This study represents the largest multi-ancestry assessment of *ITSN1* variation in Parkinson’s disease to date. We replicate the previously reported enrichment of *ITSN1* LoF case carriers in European ancestry in UKB, however, this enrichment was not observed in the GP2 or AoU European ancestry groups. Similarly, in gene-based analyses, SKAT and SKAT-O results did not support *ITSN1* loss-of-function variant burden in the GP2 European ancestry cohort. SKAT and SKAT-O showed nominally significant associations of coding variants and Parkinson’s disease in the AJ, AMR, and MDE ancestry groups in GP2, but not in the AoU or UKB datasets. Overall, these findings provide mixed support for *ITSN1* as a Parkinson’s disease risk locus.

## Introduction

Parkinson’s disease is a complex neurological disorder characterized by dopaminergic neuron loss and intra-neuronal aggregations of alpha-synuclein.^1,2^ The disease is thought to arise from an interplay between genetics and the environment, with age being the greatest risk factor. Genetic characterization of Parkinson’s disease has identified common risk variants through genome-wide association studies (GWAS),^3^ including loci in genes such as *SNCA*, *LRRK2*, and *GBA1.*^4,5^ These studies have largely been conducted in European cohorts, as these tend to be the largest and well-powered to determine an association. Emerging evidence, however, indicates that the genetic architecture of Parkinson’s disease is not uniform across populations. In a GWAS of African and African admixed populations, the *GBA1* variant rs3115534-G was found to increase risk of Parkinson’s disease in a dose-dependent manner. The same signal was not identified in non-African populations as the variant was nearly absent in those populations.^6,7^ Similar work was done for East Asian and Latin American disease cohorts, identifying novel risk loci that had not been previously discovered in European ancestry.^8–10^ A multi-ancestry meta-analysis of GWAS in these ancestries detected additional, novel potential risk loci.^11^ These findings highlight the need for genetic studies that span multiple ancestry groups to better characterize ancestry-specific risk and enhance the discovery of the genetic contributors to Parkinson’s disease.

While GWAS have identified numerous common risk variants across different populations, rare pathogenic variants play a substantial role in characterizing genetic determinants of Parkinson’s disease, often associated with monogenic or sporadic forms of the disease.^12^ These variants typically have higher effect sizes at considerably low frequency in a given population (MAF < 1%), limiting their detection in per-variant association studies.^13^ Gene-based collapsing analyses function by aggregating rare variants in a gene to improve the power to detect their association with disease. Recent studies suggest rare (MAF < 0.1%) LoF variants in *ITSN1* conferred a greater than 7-fold increased risk of Parkinson’s disease.^14,15^ *ITSN1* is located on chromosome 21 and part of the intersectin adaptor protein family, with roles in the regulation of endocytosis and cell-signalling pathways, apoptosis, and cytoskeleton rearrangement.^16,17^ It is a membrane spanning protein with two known isoforms, a short isoform *ITSN1-s*, and a long isoform *ITSN1-l*, which is expressed predominantly in neurons.^18^ Prior to the gene’s association with Parkinson’s disease, earlier reports linked deficiencies in *ITSN1* to neurodevelopmental disorder, including autism spectrum disorder and Down syndrome.^18^

While one study aimed to expand the investigation of rare LoF *ITSN1* variants with Parkinson’s disease in ancestries other than European, it was limited by a small sample sizes.^14^ To address this gap, we leveraged short-read whole genome sequencing (WGS) and NeuroBooster array (NBA) data from the Global Parkinson’s Genetics Program (GP2), All of Us (AoU) and UK Biobank (UKB) to conduct the largest multi-ancestry study of *ITSN1* variants to date, comprising 64,076 Parkinson’s disease cases and 354,293 controls, including 17,481 cases and 56,254 controls of non-European ancestry. Specifically, we assessed whether the reported rare LoF burden in *ITSN1* replicates across ancestries and whether both common and rare coding variants in *ITSN1* are associated with Parkinson’s disease risk in non-European ancestry groups using single-variant logistic regression and SKAT and SKAT-O gene-collapsing analyses. We also examined the impact of coding *ITSN1* variants on reported AAO among Parkinson’s disease cases and characterized *ITSN1* variant carriers using clinical data from the UKB and GP2. Finally, we mapped LoF and Bonferroni significant variants to *ITSN1* protein domains using AlphaFold-predicted protein structure to contribute to understanding of these variants’ impact on disease.

## Materials and methods

### Cohort Design

Analysis cohorts consisted of Parkinson’s disease cases and controls from three biobanks: GP2, UKB and AoU. GP2 represents the largest global Parkinson’s disease dataset, and as a consequence, it holds more cases than controls. AoU and UKB are both national biobanks, representing the United States and the United Kingdom, respectively. The cohorts of these national biobanks better reflect the existing prevalence of Parkinson’s disease in the general population, which trends around 0.1%.^19^ A summary of case and control counts per biobank can be found in **Table 1**.

**Table 1.** Biobank Cohort Summary.

| **Databank** | **Cases** | **Controls** | **Total Samples** |
|---|---|---|---|
| GP2 WGS | 22148 | 8626 | 30774 |
| GP2 NBA | 35866 | 20435 | 56301 |
| UK Biobank (UKB) | 4170 | 192859 | 197029 |
| All of Us (AoU) | 1892 | 132373 | 134265 |
| Total | 64076 | 354293 | 418369 |
| Meta-analysis<sup>a</sup> | 24040 | 140999 | 165039 |

Parkinson’s disease cases and controls used in the analysis. GP2: Global Parkinson’s Genetics Program; NBA: NeuroBooster Array; WGS: Whole genome sequencing
<sup>a</sup>Meta-analysis combines samples from GP2 WGS and AoU

For our primary analysis cohort, we used GP2’s Release 11, with samples from four distinct study types: Monogenic, Case/Control, Genetically Enriched, and Brain Bank.^20^ For participants with both WGS and NBA data available, WGS data were prioritized to ensure that no individual was represented more than once in the analysis cohort. For the replication cohorts, we used UKB 500K WGS and AoU Release 8 WGS.^21,22^ UKB Parkinson’s disease cases were determined from a non-null value in data field 42032, “Date of Parkinson’s disease report.” AoU cases were confirmed with a non-null value for concept “Parkinson’s disease”, which consists of aggregations of electronic health record (EHR) data from ICD-10 and ICD-9 records in CIEL (Columbia International eHealth Laboratory) and SNOMED (Systemized Nomenclature of Medicine). For both the UKB and AoU datasets, controls were first filtered to those without history of Parkinson’s or other parkinsonisms, then to those 60 or older to age-match to cases. Exclusion criteria per dataset is present in **Supplementary Table 1**. For the GP2 data, age at sample collection was used for age. For the UKB and AoU data, age at study recruitment and age at study consent, respectively, were used for age.

### Variant and Sample Level Quality Control

For the GP2 data, heterozygosity cutoff was set at [-0.15, 0.15] to remove samples that deviate 0.15 upstream and downstream of the average. Sex concordance was done with 0.25 and 0.75 for inclusion, and haplotypes were also removed at *P* < 1 × 10^−4^. GP2 NBA was imputed on the TOPMed Imputation Server using a TOPMed-r3 reference panel and Minimac4 imputation.^23^ For AoU and UKB WGS, data were processed with the DRAGEN (v 3.7.8) pipeline. For UKB, sex concordance was done with the ratios 0.30 and 0.70 for inclusion, and for AoU it was done using self-reported sex at birth. For all WGS datasets, joint-called pVCFs were left-aligned, normalized and split at multiallelic positions. Variants with callrate < 95% and read-depth < 10 were pruned. Related samples were removed using KING kinship coefficient to prune closer than 3rd degree relatives.^24^ Datasets were then subset into nine genetic ancestry groups inferred with the GenoTools custom ancestry prediction pipeline^25^: African Admixed & Caribbean (AAC),

African (AFR), Ashkenazi Jewish (AJ), Admixed American/Latin American (AMR), Central Asian (CAS), East Asian (EAS), European (EUR), Middle Eastern (MDE), and South Asian (SAS). Groups with fewer than 20 participants in either cases or controls were not included in the analyses. These excluded groups were CAS, EAS, MDE, and SAS in AoU, and AAC, AMR, CAS and EAS in UKB. Case and control counts by ancestry, as well as age and age at onset summary, can be found in **Supplementary Table 2.**

### Variant Analysis Pipeline

All cohorts underwent the same analysis pipeline. For each ancestry group, PLINK2-formatted files were subset to the *ITSN1* gene region, flanked by 100 kb. We applied a minor allele count (MAC) of 1 to retain very rare variants and no maximum MAF to retain common variants. We used Ensembl’s Variant Effect Predictor (VEP v. 115)^26^ for variant annotation. Consequences were prioritized using the --flag-pick-allele option with default pick order, and the consequence tagged with *PICK*=1 was retained for each variant. The --flag-pick-allele selects the highest-ranking annotation per variant according to a predefined list that prioritizes Matched Annotation from NCBI and EBI (MANE) transcripts first. Annotation parameters and pick order information are provided in **Supplementary Table 3**.

Annotated variants were then filtered to coding and splice-region variants with predicted moderate and high VEP IMPACT rating to focus on likely pathogenic variants.^27^ Qualifying variants included consequences such as splice donor and acceptor variants, as well as stop-gain, missense and frameshift variants. We also annotated variants as high- or low-confidence LoF using the LOFTEE plugin, a variant annotation tool that applies a series of filters to predict LoF events.^28^ We considered high-confidence LoF variants as likely pathogenic. Qualifying variants were then used to filter PLINK filesets to create final analysis filesets restricted to those variants. A list of qualifying variant consequences is available in **Supplementary Table 4**.

To test for both common and rare *ITSN1* variant association with Parkinson’s disease, our analysis was split into two branches. Logistic regression was performed on each variant within ancestry-specific PLINK filesets using PLINK2’s generalized linear model (GLM) module with Firth fallback option, to identify any single-variant associations with Parkinson’s disease that would be otherwise hidden in the gene-collapsing model. Applying Firth penalizes regression in rare variants, controlling for false positives and reducing bias in the model.^29^ All single-variant test p-values were corrected for multiple-testing with Bonferroni. The same fileset was converted to VCF, and then aggregated variant effects were tested using the SKAT and SKAT-O modules through RVTests (v. 2.1.0).^30^ We later performed a follow-up SKAT and SKAT-O analysis in the GP2 and AoU datasets to focus strictly on variants that were predicted to be high confidence LoF with LOFTEE and had a maximum MAF of 0.1%. We were unable to run this follow-up test in UKB. Both the gene-collapsing and association analyses used sex and principal components (PCs) one through five as covariates. Age was excluded as a covariate from all analysis cohorts due to high missingness in the GP2 cohort.

To facilitate comparison with previous studies by Spargo *et al*.^14^ and Skuladdotir *et al*.^15^, we evaluated all previously reported *ITSN1* variants to determine whether they were present in our final dataset and, if not, whether they were in samples that were removed through cohort filtering. The variants from these studies are referred to as ‘previously published’ in the results.

For the GP2 and AoU cohorts, we also performed a linear regression to test the association of qualifying ITSN1 variants with AAO of Parkinson’s disease using PLINK2’s GLM module. For the GP2 dataset, AAO was taken from reported values. For AoU, AAO was generated from the difference in years between the earliest Parkinson’s disease condition start date and date of birth. AAO data was available for all AoU cases, and approximately 75% of GP2 cases. Sex and PCs one through five were used as the covariates.

### Power Calculation

Power analyses were performed for each dataset using the ‘Power_Logistic’ function in the SKAT R package (v. 2.2.5). Power was estimated separately for each ancestry group, assuming a disease prevalence of 1% (0.01), a maximum odds ratio of 3.0, causal variant proportions ranging from 0.005 to 0.10, and MAF thresholds ranging from 0.0002 to 0.05. To account for multiple testing, Bonferroni corrected significance thresholds were calculated separately for each ancestry as α = 0.05 divided by the number of variants included in the corresponding single-variant association analyses.

### Meta-Analysis

To increase power for our multi-ancestry gene-collapsing analyses, ancestry-specific meta-analyses were performed by combining summary statistics from the GP2 and AoU datasets for meta-analysis burden testing with REMETA (v. 0.11.2).^31^ Only five ancestries common across both datasets were included: AAC, AFR, AJ, AMR, and EUR. Variants were tested with three masks: missense, LoF and missense plus LoF. Single-variant association summary statistics were generated separately within each ancestry and dataset using REGENIE’s (v. 4.1.2) step two with no prior step one predictions.^32^ Linkage disequilibrium (LD) matrices were then constructed for each ancestry-dataset combination with REMETA’s ‘--no-buffer’ option. LD matrices and the corresponding ancestry-specific summary statistics were then combined using REMETA’s gene module to perform gene-based burden, SKAT, and SKAT-O meta-analyses of missense and LoF variants. The SKAT and SKAT-O tests were restricted to a maximum MAF of 0.1% to mirror earlier analyses.

### In-Silico Protein Structure Prediction

We predicted the 3D structure of *ITSN1* and mapped identified genetic variants using AlphaFold3^33^ on the NIH Biowulf high-performance computing (HPC) cluster. We retrieved the *ITSN1* protein sequence (UniProt ID: Q15811) to construct the AlphaFold3 input JSON file. To optimize prediction robustness, we utilized AlphaFold3’s inference pipeline by generating a multiple sequence alignment (MSA), followed by five independent model inference runs initiated with distinct random seeds. We then selected the model with the highest ranking score for visualization in the PyMOL v. 2.6.0 Molecular Graphics System. We annotated structural domains based on InterPro entries, mapping the EF-Hand 1 (EH 1), EF-Hand 2 (EH 2), five grouped Src Homology 3 (SH3 1-5), Dbl homology, (DH), Pleckstrin homology (PH), and C2 domains.^34^ The EH and SH3 domains are often associated with endocytic proteins.^17^

### Variant Carrier Investigation

Finally, we performed deep clinical phenotyping on Parkinson’s disease carriers of variants that passed Bonferroni correction (*BONF* < 0.05) as well as carriers of any predicted LoF variants. For carriers in the GP2 dataset, we explored the extended clinical data, which included data on demographics, family history, and cognitive and motor scores like the Unified Parkinson’s Disease Rating Scale (UPDRS) and Movement Disorder Society UPDRS (MDS-UPDRS), Mini-Mental State Examination (MMSE), and Montreal Cognitive Assessment (MoCA). For UKB, we looked at family and individual history of disease. We were unable to use AoU clinical data due to too few participants (less than ten participants) having variants that passed Bonferroni correction. We also investigated if any GP2 LoF variant carriers fell into any families within the GP2 cohort, but did not identify any. Finally, differences in LoF variant carrier frequencies between cases and controls were evaluated using two-sided Fisher’s exact tests, with ORs and 95% confidence intervals estimated from the corresponding 2×2 contingency tables for each ancestry where we identified LoF variants.

## Results

### Published *ITSN1* variants and novel non-European LoF variants are identified across biobanks

We identified a total of 1,142 unique *ITSN1* variants across the three biobanks. Missense variants made up 90.6% of this total, followed by frameshift (3.1%), stop-gained (2.2%), splice donor (2.0%), inframe deletion (1.1%), splice acceptor (0.7%), inframe insertion (0.18%), and protein altering variants (0.09%). 813 variants were annotated in the AoU dataset, 625 in UKB, 317 in the GP2 WGS dataset and 108 in the GP2 NBA dataset **(Supplementary Table 5)**. Most *ITSN1* variants were rare (MAF<0.01), with only six common variants consistently observed in all ancestries: rs547639837, rs1240291912, rs56279221, rs142361441, rs147036952, rs143723211. All identified variants along with per-ancestry case and control frequencies by biobank are present in **(Supplementary Table 6)**.

Across the three biobanks, we observed 52/91 *ITSN1* variants that have been previously published in studies on Parkinson’s disease.^14,15^ Of the 39 variants not replicated, 31 were identified in UKB participants who were filtered out of the analysis cohort, and five were reported in deCODE and the 100,000 Genomes Project, datasets not included in the present study. The remaining three variants were singletons, including two observed in AoU controls and one identified in UKB controls. Failure to identify these variants may reflect differences in composition of the cohort, including our stringent control selection criteria restricting to individuals aged over 60 years, as well as sample dropout between data releases.

Thirteen previously published variants were present in the GP2 data. Six of those variants were originally found in the AMP-PD dataset^35^ and are reported again here due to the inclusion of AMP-PD data in the GP2 dataset. The remaining seven have only been published in AoU, UKB, 100K Genomes, or deCODE. These seven included three frameshift, two stop-gain, one missense, and one splice donor variant **(Supplementary Table 7).**

We further explored high-confidence LoF variants for each cohort. In the GP2 data, we identified 22 LoF variants, including 11 previously reported. Of the remaining novel variants, 6 were present only in ancestries other than European. For the AoU data, there were 20 novel variants out of 25 total LoF variants. The UKB yielded the fewest novel LoF variants, which is expected given its inclusion in prior studies. We found 9 novel variants out of 51 total variants, including two novel stop-gain variants, one in SAS ancestry (chr21:33772141:C:T; hg38; p.Gln375Ter; c.1123C>T) and the other in AFR ancestry (chr21:33883649:C:T; hg38; p.Arg1552Ter; c.4654C>T) within this largely European cohort. Information on LoF variants identified within each biobank is present in **Supplementary Table 8**.

Previous studies have reported enrichment of *ITSN1* LoF variants in Parkinson’s disease cases, with carrier frequencies of 0.15%^15^ and 0.24%^14^ compared with 0.018% and 0.02% in controls, respectively. Cogan *et al*.^36^ reported a comparable LoF carrier frequency of 0.14% among Parkinson’s disease probands. We similarly observed a LoF variant carrier frequency of 0.11% in GP2 European Parkinson’s disease cases versus 0.04% in controls (**Table 2**). Despite comparable case frequencies, we did not observe a significant association between *ITSN1* LoF variant carrier status and Parkinson’s disease risk within the GP2 or AoU datasets, however we did reproduce the significant signal in the UKB European dataset with a lower OR of 4.37 and a p-value of 0.0036, compared to previously published ORs ranging from 7 to 10 (**Table 3**).

**Table 2.** Variant annotation, association, and burden summary per ancestry.

|  |  |  | **Gene Collapsing Tests (SKAT/SKAT-O)** |  |
| **Ancestry** | **# of Variants** | **Significant\* Variants** | **Significant for Coding** | **Significant for LoF** |
|---|---|---|---|---|
| **GP2 Whole Genome Sequencing Release 11** |  |  |  |  |
| AAC | 9 | 0 | None | NA<sup>a</sup> |
| AFR | 47 | 0 | None | None |
| AJ | 14 | 1 (0)<sup>b</sup> | None | None |
| AMR | 26 | 1 (0) | SKAT-O | NA |
| CAS | 27 | 0 | None | None |
| EAS | 55 | 1 (0) | None | None |
| EUR | 175 | 1 (0) | None | None |
| MDE | 36 | 1 (0) | None | NA |
| SAS | 11 | 0 | None | NA |
| **GP2 Neurobooster Array Release 11** |  |  |  |  |
| AAC | 18 | 0 | None | NA |
| AFR | 22 | 0 | None | NA |
| AJ | 7 | 1 (0) | SKAT-O | NA |
| AMR | 17 | 0 | None | NA |
| CAS | 7 | 0 | None | NA |
| EAS | 15 | 1 (0) | None | NA |
| EUR | 60 | 1 (0) | None | NA |
| MDE | 5 | 1 (1) | SKAT, SKAT-O | NA |
| SAS | 4 | 0 | None | NA |
| **All of Us Release 8 Whole Genome Sequencing** |  |  |  |  |
| AAC | 113 | 91 (1) | None | None |
| AFR | 89 | 73 (0) | None | None |
| AJ | 42 | 3 (0) | None | None |
| AMR | 102 | 46 (1) | None | NA |
| EUR | 467 | 159 (0) | None | SKAT, SKAT-O |
| **UK Biobank 500K Whole Genome Sequencing** |  |  |  |  |
| AFR | 14 | 1 (0) | None | NA |
| AJ | 17 | 3 (0) | None | NA |
| EUR | 592 | 37 (1) | None | NA |
| SAS | 33 | 4 (0) | None | NA |

Summary of all analyses run for across biobanks, per ancestry. Significant Variants come from the results of the per-variant logistic regression. The gene collapsing test columns list which test was significant at *P* < 0.05 for that specific ancestry run. GP2: Global Parkinson’s Genetics Program; NBA: NeuroBooster Array; WGS: Whole genome sequencing. Ancestry Definitions: AAC: African American/Caribbean, AFR: African, AJ: Ashkenazi Jewish, AMR: Latino and Indigenous Americas, CAS: Central Asian, EAS: East Asian, EUR: European, MDE: Middle Eastern, SAS: South Asian.
<sup>\*</sup>Significant at *P* < 0.05
<sup>a</sup>NA represents a test that could not be run.
<sup>b</sup>Value in parentheses are significant variants that passed Bonferroni correction

**Table 3.**
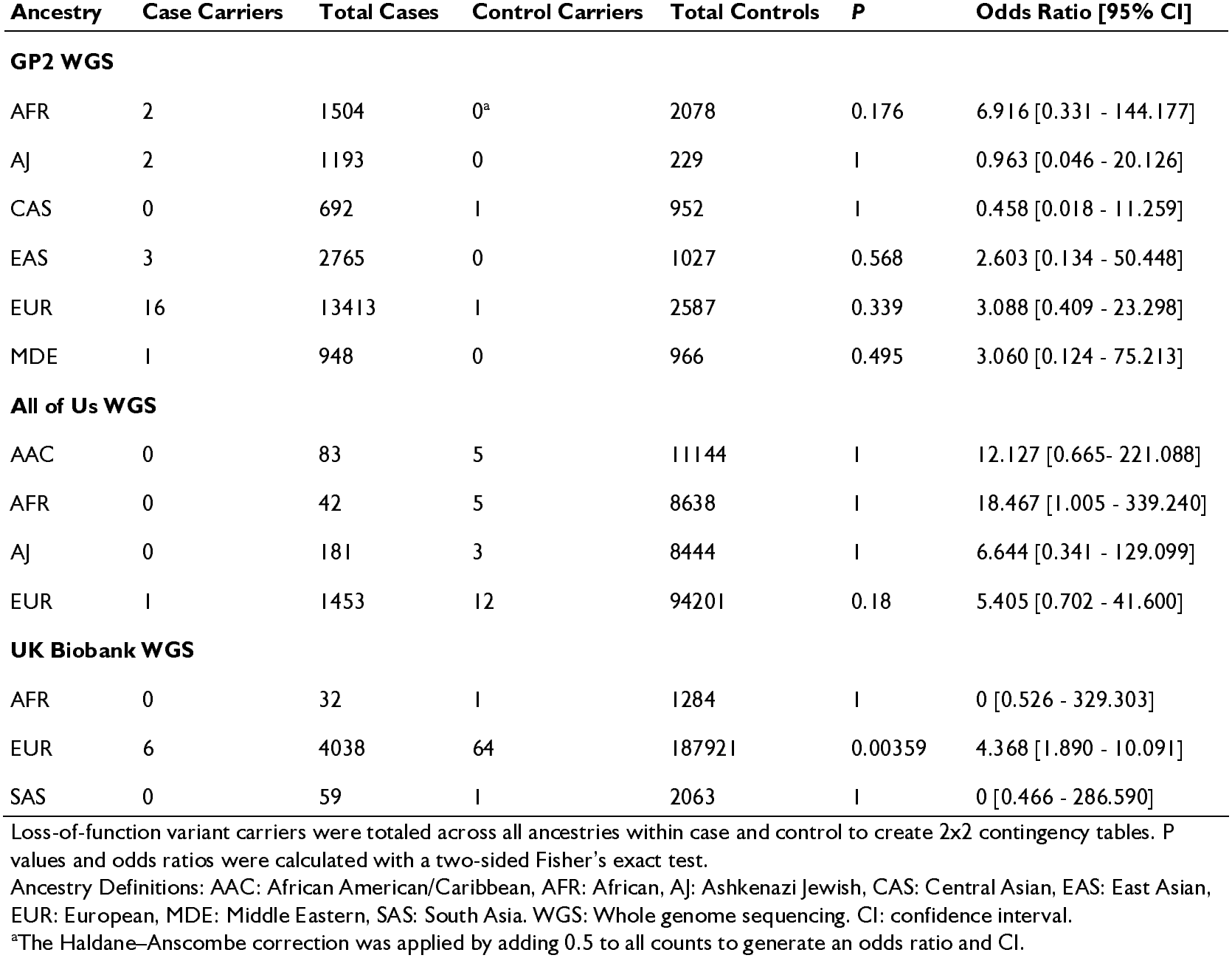
Loss-of-function variant case and control carrier analysis.

### Few single-variant associations survived multiple-testing correction

We performed a per-variant logistic regression for 1,142 unique *ITSN1* variants across all three biobanks within each ancestry group. 426 variants passed nominal significance (*P* < 0.05), of which 45 were in UKB, 9 in GP2 and 372 in AoU. Only four variants passed Bonferroni correction: rs56279221 in MDE in the GP2 NBA cohort, rs747205867 in AAC and (chr21:33775089:A:G; hg38) in AMR in the AoU cohort, and rs779207769 in EUR in UKB (**Table 4**). rs56279221 did not reach significance in the MDE GP2 WGS (*P* = 0.16; *BONF* = 1; *95% CI* = [0.15460 – 0.732279]), so this may represent a spurious association.

**Table 4.**
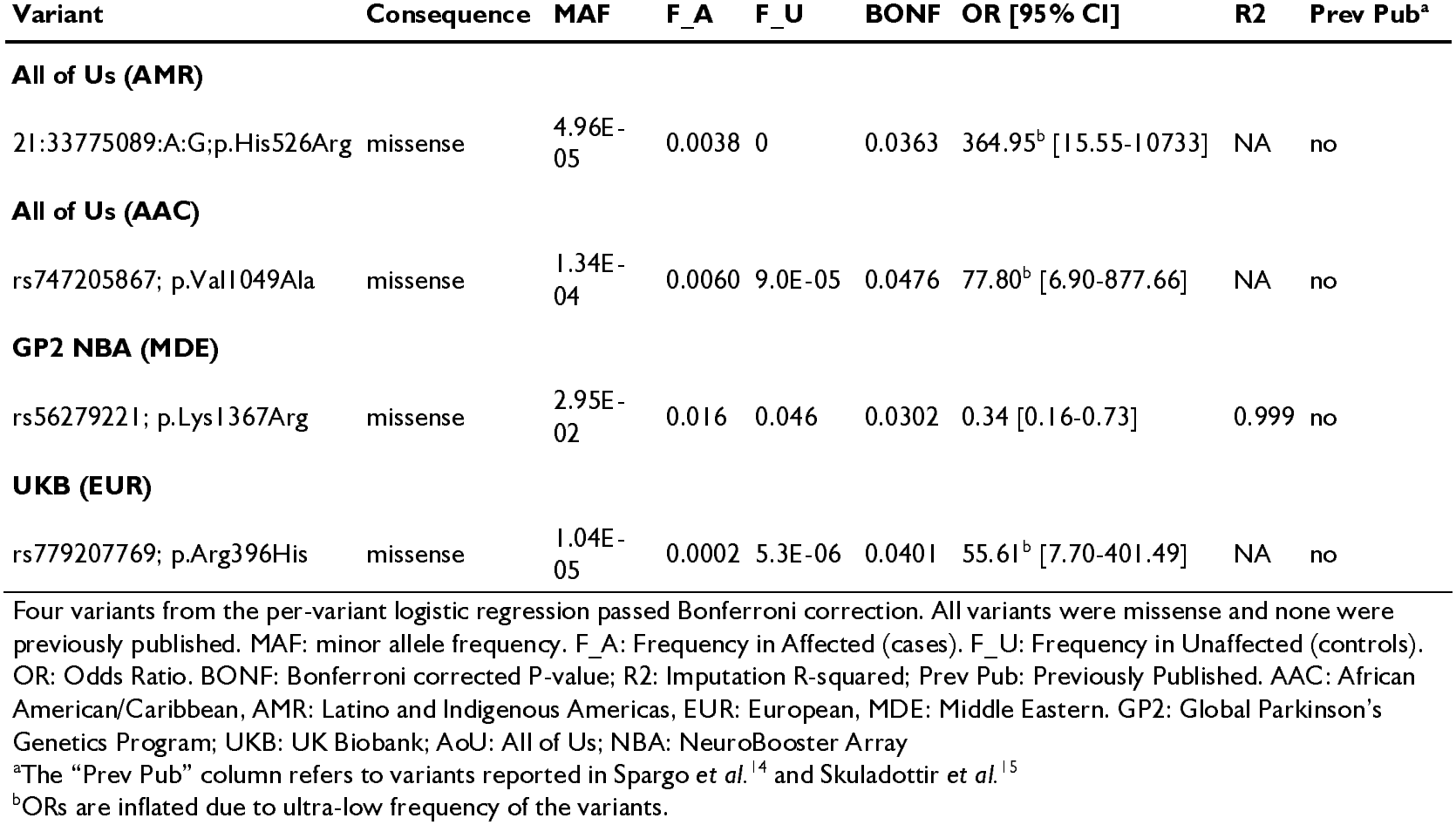
Variants passing Bonferroni correction in the single variant association test.

| **Variant** | **Consequence** | **MAF** | **F_A** | **F_U** | **BONF** | **OR [95% CI]** | **R2** | **Prev Pub<sup>a</sup>** |
|---|---|---|---|---|---|---|---|---|
| **All of Us (AMR)** |  |  |  |  |  |  |  |  |
| 21:33775089:A:G;p.His526Arg | missense | 4.96E-05 | 0.0038 | 0 | 0.0363 | 364.95<sup>b</sup> [15.55-10733] | NA | no |
| **All of Us (AAC)** |  |  |  |  |  |  |  |  |
| rs747205867; p.Val1049Ala | missense | 1.34E-04 | 0.0060 | 9.0E-05 | 0.0476 | 77.80<sup>b</sup> [6.90-877.66] | NA | no |
| **GP2 NBA (MDE)** |  |  |  |  |  |  |  |  |
| rs56279221; p.Lys1367Arg | missense | 2.95E-02 | 0.016 | 0.046 | 0.0302 | 0.34 [0.16-0.73] | 0.999 | no |
| **UKB (EUR)** |  |  |  |  |  |  |  |  |
| rs779207769; p.Arg396His | missense | 1.04E-05 | 0.0002 | 5.3E-06 | 0.0401 | 55.61<sup>b</sup> [7.70-401.49] | NA | no |

Four variants from the per-variant logistic regression passed Bonferroni correction. All variants were missense and none were previously published. MAF: minor allele frequency. F\_A: Frequency in Affected (cases). F\_U: Frequency in Unaffected (controls). OR: Odds Ratio. BONF: Bonferroni corrected P-value; R2: Imputation R-squared; Prev Pub: Previously Published. AAC: African American/Caribbean, AMR: Latino and Indigenous Americas, EUR: European, MDE: Middle Eastern. GP2: Global Parkinson’s Genetics Program; UKB: UK Biobank; AoU: All of Us; NBA: NeuroBooster Array
<sup>a</sup>The “Prev Pub” column refers to variants reported in Spargo *et al.*<sup>14</sup> and Skuladottir *et al.*<sup>15</sup>
<sup>b</sup>ORs are inflated due to ultra-low frequency of the variants.

**Table 5.**
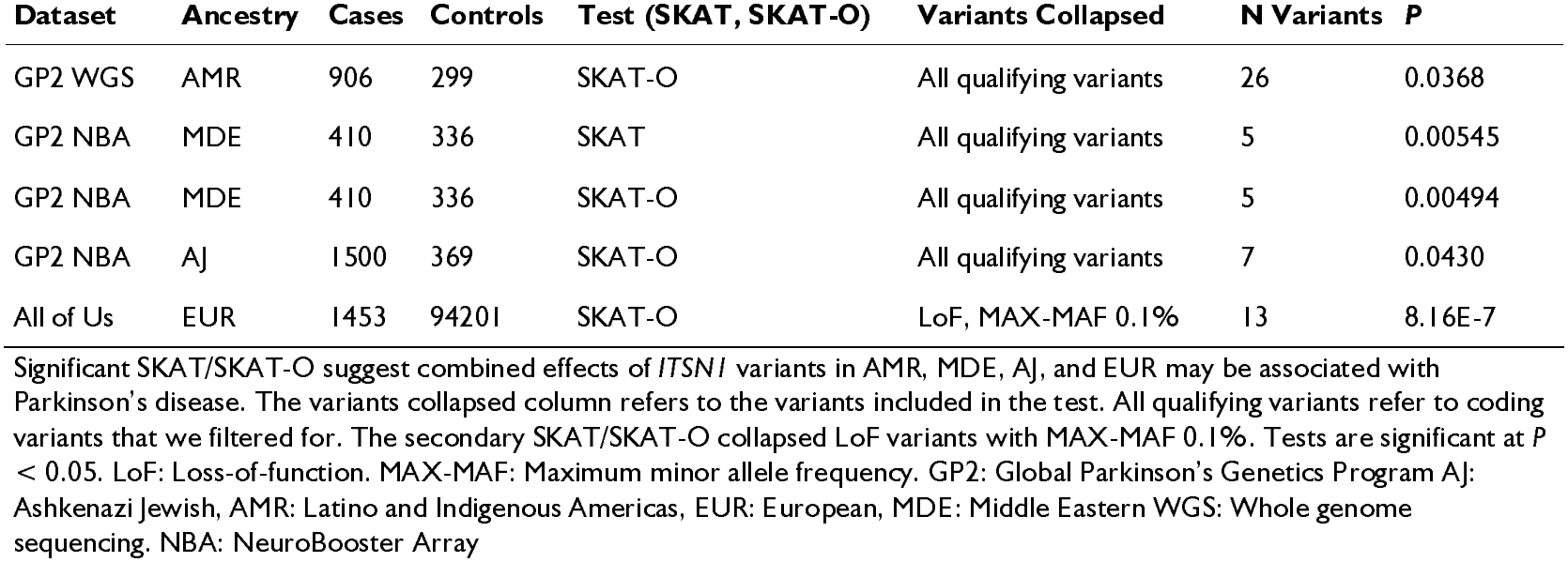
Significant SKAT and SKAT-O Results.

### SKAT replicates *ITSN1* LoF burden in AoU European ancestry, with limited evidence in non-Europeans

To further understand the association of rare *ITSN1* variants with Parkinson’s disease status, we performed a gene-collapsing analysis with the SKAT and SKAT-O tests to collapse *ITSN1* variants and assess their cumulative impact on disease. The SKAT-O offers more flexibility when the number of causal vs non-causal variants is unknown, as it behaves like a burden test when a majority of variants are causal, resulting in increased power compared to SKAT.^37^ In the GP2 NBA data, *ITSN1* variants in MDE ancestry were associated with Parkinson’s disease for both the SKAT (*P* = 0.0054) and SKAT-O (*P* = 0.0049). The test in the AJ population was significant only for the SKAT-O result (*P* = 0.043). For the GP2 WGS data, the SKAT-O result showed significant *ITSN1* variant association in the AMR population. Notably, the AJ and MDE signal observed in the NBA dataset was not present in the GP2 WGS data.

Our follow-up SKAT and SKAT-O analysis on predicted LoF variants with maximum MAF of 0.1% was significant in the AoU dataset for only the European ancestry group (*SKAT P* = 3.43E-7; *SKAT-O P* = 8.16E-7). Interestingly, this strong signal was more significant in the SKAT analysis, which performs better than SKAT-O when there is a mix of causal and non-causal variants.^38^ Kernel test results are present in **Supplementary Table 9**. The ancestry-stratified SKAT and SKAT-O meta-analysis combining the GP2 and AoU datasets identified AMR as the only population with significant meta SKAT (*P* = 0.034) and meta SKAT-O (*P* = 0.014) associations for missense variants at a maximum MAF of 0.1%. No significant meta-analysis signals were observed for LoF variants. Meta-analysis results are present in **Supplementary Table 10**.

### No *ITSN1* variant is robustly associated with age at onset after correction

LoF variants in *ITSN1* variants have been previously associated with a lower age of Parkinson’s disease onset.^14^ We performed linear regression for *ITSN1* variants in Parkinson’s disease carriers for ancestry cohorts in AoU and GP2, using AAO as a target variable. In the GP2 cohort, 11 variants were nominally associated (*P* < 0.05) with a lower AAO of Parkinson’s disease

(Supplementary Table 11). Nine of these variants were associated with earlier age of Parkinson’s disease onset, while two were associated with later age at onset–one in CAS ancestry and the other in EUR ancestry. In the AoU cohort, only one variant in the AJ population passed the nominal significance threshold. Skuladottir *et al.*^15^ reported a mean AAO approximately 8 years earlier in *ITSN1* LoF carriers (62 vs 70 years, *P* = 0.022) when compared to non-carriers, and Spargo *et al*.^14^ observed a similar median earlier-onset trend (64 vs 70; *P* = 0.05). Our per-variant AAO p-values were not robust to multiple testing corrections in any ancestry.

### *ITSN1* variant carriers present with typical, treatment-consistent Parkinson’s disease

The missense variant rs56279221 (chr21:33867258:A:G; hg38) appears in 12 Parkinson’s disease cases in the GP2 cohort, with one carrier being homozygous for the alternate allele. Four carriers report family history of Parkinson’s disease. In the GP2 NBA cohort case control analysis, this variant had a suggestive risk-reducing effect (*OR* = 0.34; *95% CI* = [0.15 - 0.73]) for Parkinson’s disease in MDE ancestry. The imputation quality score (*R*^2^) for this variant is over 90%. This effect, however, was not replicated in the GP2 WGS MDE group, where we have a larger sample size. Three rs56279221 carriers have extended clinical data available. The severity of their Parkinson’s disease, scored by Hoehn and Yahr (H&Y) scale, ranged from mild disease severity (1.5) to mid-stage Parkinson’s that affects daily activities (3). The homozygous carrier scored a maximum MMSE total score of 30, corresponding to normal cognitive function. There were no MMSE scores for heterozygous carriers; however, one heterozygous carrier had a MoCA score of 24, which is suggestive of mild cognitive impairment.

A missense variant in the UKB cohort, rs779207769 (chr21:33772205:G:A; hg38), was observed in two heterozygous carriers of European ancestry. Both carriers have a family history of heart disease on the paternal side, but no reported history of Parkinson’s disease or other neurological disorder. Both carriers have the ICD-10 code R26.8, “Other and unspecified abnormalities of gait and mobility” which may suggest a more advanced stage of the disease. One carrier also had the secondary ICD-10 code R29.6 “Tendency to fall, not elsewhere classified.”

Extended clinical data were available for eleven LoF variant carriers in the GP2 WGS cohort. Two samples were in Ashkenazi Jewish (AJ) ancestry, one in African (AFR) ancestry, two in East Asian (EAS) and the remaining six are European (EUR). AAO values ranged from 32 to 60 years, agreeing with previous reports of a lower age of Parkinson’s disease onset for LoF *ITSN1* variant carriers.^14^ A family history of Parkinson’s disease was reported in one AJ carrier and two EUR carriers, with one EUR and one AJ carrier having a first degree relative with Parkinson’s disease. Four carriers, one in EAS and three in EUR, had H&Y stage scores. The severity of their Parkinson’s disease ranged from mild disease severity (*H&Y* = 1-2) to mid-stage Parkinson’s that affects daily activities (*H&Y* = 3). Overall, the available clinical data for LoF variant carriers are consistent with typical presentation of Parkinson’s disease, characterized by rigidity, bradykinesia, and rest tremor. Among LoF variant carriers with available data, rigidity was present in 100% (8/8), bradykinesia in 86% (6/7), and rest tremor in 83% (5/6). Dopamine agonist and levodopa use was common among carriers with medication information, and supportive drug responses were positive. The typical, treatment-consistent presentation of our carriers aligns with Cogan *et al.*^36^, who described five carriers from three families with classic, L-dopa-responsive Parkinson’s disease and good response to deep-brain stimulation, and with the three Baylor cases reported by *Spargo et al.*^14,36^ It is important to note however that our interpretation is limited by sparsity across clinical measures and heterogeneity of non-null measurements amongst carriers. Clinical data described can be found in **Supplementary Table 12**.

## Discussion

This study represents the largest multi-ancestry assessment of *ITSN1* variation in Parkinson’s disease to date. We highlight 1,142 unique coding variants, including 40 novel predicted LoF *ITSN1* variants across three biobanks: 11 in GP2, 20 in AoU and 9 in UKB. 18 of these novel variants were observed exclusively in non-European populations. Consistent with prior work, *ITSN1* LoF carriers in our study exhibited relatively early disease onset, as well as typical Parkinson’s disease phenotype. While we reproduce the significant enrichment of the LoF *ITSN1* variant carriers previously reported in UKB’s European ancestry,^14,15^ and report significant LoF variant burden in AoU European ancestry, we do not see any association of LoF variants with Parkinson’s disease in the GP2 European ancestry group. For non-European populations however, we report an association between coding *ITSN1* variant burden and Parkinson’s disease in the AJ, AMR, and MDE populations only within the GP2 data. When gene-based tests were meta-analyzed, we saw a significant association of missense variants in the AMR population in GP2 WGS. Due to lack of agreement of associations within cohorts and across ancestry groups, these findings provide mixed support for *ITSN1* as a Parkinson’s disease risk locus.

### Considerations with rare variant study methodology

In rare variant studies, subtle differences in methodology can influence downstream results. For variant annotation, we prioritized consequences on well-curated MANE Select transcripts (see Methods) rather than selecting the most severe predicted consequence across all transcripts. A variant may be given a different consequence in similar studies depending on the annotation strategy used. For example, the variant chr21:33750252:A:G (hg38) was classified as a LoF splice acceptor in a previous study,^15^ but annotated as a synonymous variant in another.^14^ We chose our method to avoid preferential selection of more deleterious consequences, which could inflate the true number of pathogenic *ITSN1* variants.

Another important consideration is selection of variants for the gene-collapsing analysis. Consistent with Spargo *et al.*’s^14^ observation that combining protein-truncating variants (PTVs) with missense variants can obscure a PTV-specific effect, our missense-dominated qualifying-variant set reduced sensitivity to the LoF signal that drove prior reports. We therefore also report a LOFTEE-restricted SKAT/SKAT-O gene-collapsing analysis (see Methods). As a result of this follow-up analysis we detected a positive signal in the AoU European group that was obscured in the first collapsing test. Interestingly, our SKAT/SKAT-O meta-analysis identified a significant burden signal for missense variants in the AMR population at a maximum MAF of 0.1%, however no significant meta-analysis signals were observed for LoF variants in any ancestry. Predicted LoF variants were predominantly ultra-rare (MAF < 1E-4), and many were observed in only a single cohort, with only 3 variants overlapping between datasets. This heterogeneity in variant composition and carrier frequencies reduces the power to detect consistent gene-level associations across studies.^39^

Biobank studies can also be affected by participation bias. For example, Schoeler *et al*.^40^ demonstrated that the UK Biobank differs substantially from the general UK population and showed that accounting for participation bias through weighting by the inverse probability of being chosen for the study, altered SNP effect size estimates and downstream genetic analyses. These findings underscore the importance of minimizing participation bias when recruiting for biobanks, alongside continued efforts to expand the size of multi-ancestry cohorts.

### The impact of missense variants in *ITSN1* is still unclear

Mechanistically, *ITSN1* is a synaptic-vesicle endocytosis scaffold protein. Spargo et al.^14^ showed that loss of the *Drosophila* ortholog *Dap160* exacerbates α-synuclein-induced degeneration and that *ITSN1* physically interacts with α-synuclein, situating *ITSN1* alongside SNCA, LRRK2, SYNJ1, DNAJC6, and VPS35 in vesicle-trafficking Parkinson’s disease biology. In neurodevelopment disorder, missense variants in *ITSN1* have been reported to fall into a constrained region at its C-terminus (amino-acid 1199–1722), which are suggested to increase risk of disease along with LoF variants.^18^ Our results do not provide evidence for a specific functional domain mediating Parkinson’s disease risk, as the missense variants passing correction were distributed throughout the protein rather than clustering within a particular region (**Supplementary Fig. 2**). Further functional studies will be necessary to clarify the potential role of *ITSN1* haploinsufficiency in Parkinson’s disease susceptibility.

### Rare variant studies are frequently limited by low power

Our study has several limitations, with one being limited statistical power, especially within the non-European cohorts. Spargo *et al.*^14^ estimated that approximately 17,500 cases and controls (1:1) are required for 80% power to detect an OR of 10 at α = 0.05 for *ITSN1* PTVs (cumulative MAF = 3E-4), and approximately 25,000 for an OR of 6. Although our combined cohort is large, the individual non-European ancestry groups remain small, leaving groups underpowered to estimate the effects of these ultra-rare variants. Our power calculation revealed the GP2 WGS dataset consistently had the best power to detect associations for every ancestry, however we reach 75% power for MAF in the range of 0.5% to 0.1%, and causal percentage at 3% or higher **(Supplementary Table 13)**. Consequently, estimates of effect size and statistical significance should be interpreted with caution. Furthermore, despite applying multiple testing correction to reduce false-positives, we observed an association in the GP2 NBA MDE cohort that was not replicated in the larger GP2 WGS cohort. This highlights an inherent challenge of rare variant association studies, where low carrier counts can result in limited reproducibility across cohorts.

### *ITSN1* LoF variants need to be validated in a family study

LoF *ITSN1* variants have previously been suggested as a possible cause of autosomal dominant Parkinson’s disease in a study done on a French cohort,^36^ validated by carrier analysis of three families. Whether LoF of *ITSN1* is best regarded as a high-risk factor or a monogenic gene with reduced penetrance remains open. Cogan et al.^36^ argued for the latter on the basis of multiplex pedigrees and reduced-penetrance inheritance, while noting incomplete segregation and a potential *GBA1* modifier in one family. Our multi-ancestry carrier series, including carriers with a Parkinson’s disease family history outside European cohorts, adds details to this question, although we did not identify segregating pedigrees and cannot resolve penetrance here. Clinically, these findings support the inclusion of *ITSN1* in the ongoing Parkinson’s disease gene discovery and variant interpretation efforts, at the same time highlighting the need for additional segregation and longitudinal studies to resolve the clinical significance and penetrance prior to integrating the reported variants in diagnostic or predictive settings. Follow-up work would include investigation of related non-European samples as we did not identify any families in our analysis.

**Figure 1.**
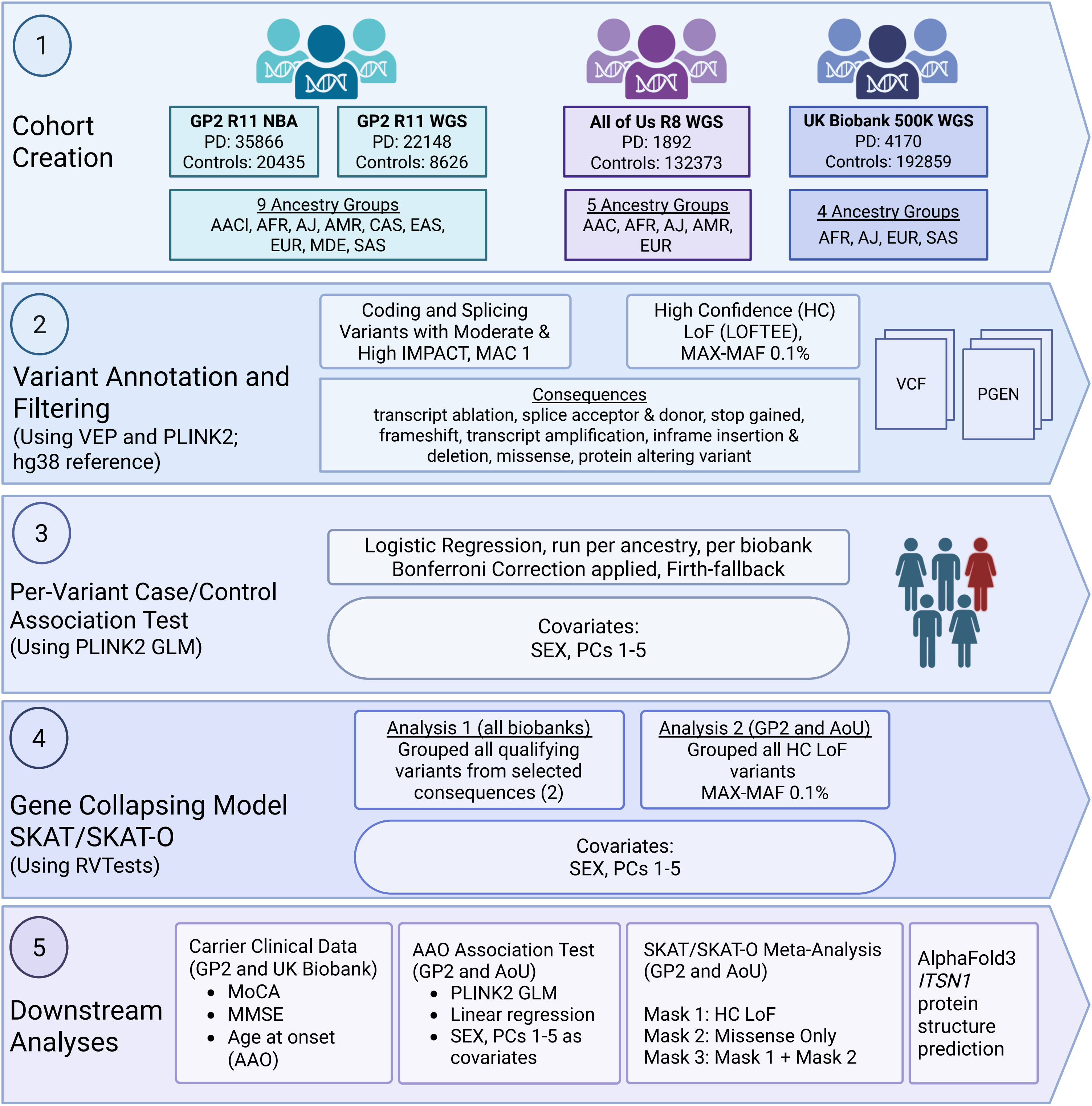
Experimental Design Workflow. (1) Ancestry groups per biobank with total case/control counts. Only ancestral groups with a minimum of 20 individuals were included in the analysis. **(2)** Variants were annotated with Ensembl’s VEP and prioritized consequences were selected. Using the LOFTEE plugin, selected variants were also annotated as high- or low-confidence LoF. **(3)** All selected variants were run through logistic regression to test for individual variant association with PD. **(4)** Variants were collapsed using the SKAT/SKAT-O tests, first with all coding variants and second only high-confidence LoF variants. **(5)** Downstream work was run dependent on data availability. Clinical data was available for GP2 and UKB, while AAO data was available only for GP2 and AoU. Ancestry Definitions: AAC: African American/Caribbean, AFR: African, AJ: Ashkenazi Jewish, AMR: Latino and Indigenous Americas, CAS: Central Asian, EAS: East Asian, EUR: European, MDE: Middle Eastern, SAS: South Asian. Biobanks: GP2: Global Parkinson’s Genetics Program, AoU: All of Us, UKB: UK Biobank. NBA: NeuroBooster Array; WGS: Whole genome sequencing

## Data availability

Data used in the preparation of this article were obtained from the Global Parkinson’s Genetics Program (GP2; https://gp2.org), Specifically, we used Tier 2 data from GP2 release 11 (<u>10.5281/zenodo.17753486</u>). GP2 data can be accessed through AMP PD (https://amp-pd.org).

This study used data from the *All of Us* Research Program’s Controlled Tier Dataset v8, available to authorized users on the Researcher Workbench (https://workbench.researchallofus.org/).

The data that support the findings of this study are available in UK Biobank. Access to these data can be obtained by application through the UK Biobank Access Management System.

All code generated for this article, and the identifiers for all software programs and packages used, are available on GitHub https://github.com/GP2code/ITSN1-PD/ and were given a persistent identifier via Zenodo https://doi.org/10.5281/zenodo.21649603.

## Acknowledgements

We gratefully acknowledge All of Us participants for their contributions, without whom this research would not have been possible. We also thank the National Institutes of Health’s All of Us Research Program for making available the participant data examined in this study. We received an exception (Record #236) to the Data and Statistics Dissemination Policy from the All of Us Resource Access Board.

This research was supported [in part] by the Intramural Research Program of the National Institutes of Health (NIH). The contributions of the NIH author(s) are considered Works of the United States Government. The findings and conclusions presented in this paper are those of the author(s) and do not necessarily reflect the views of the NIH or the U.S. Department of Health and Human Services.

This work also utilized the computational resources of the NIH HPC Biowulf cluster (https://hpc.nih.gov).

## Funding

This project was supported by the Global Parkinson’s Genetics Program (GP2; https://gp2.org). GP2 is funded by the Aligning Science Across Parkinson’s (ASAP) (https://ror.org/03zj4c476) initiative and implemented by The Michael J. Fox Foundation for Parkinson’s Research (MJFF) (https://ror.org/03arq3225). For a complete list of GP2 members see https://doi.org/10.5281/zenodo.7904831.

This research has been conducted using the UK Biobank Resource under Application Number 33601.

