## Supplementary Figure 1 for "Association of *ITSN1* variants with Parkinson’s disease risk and onset in large-scale biobank data"

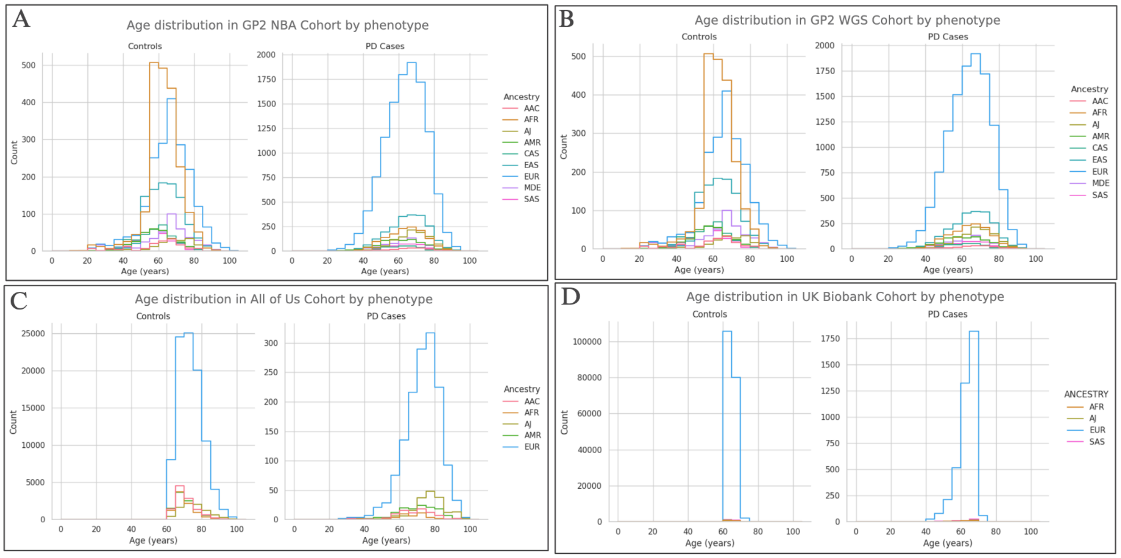


**Supplementary Figure 1 - Age Distribution Graphs**. PD cases and non-PD controls were plotted by age within each ancestry group present in this study. (A) Age distribution chart for GP2 NBA data. (B) Age distribution chart for GP2 WGS data. (C) Age Distribution Chart for All of Us data. (D) Age Distribution Chart for UK Biobank data. The GP2 dataset has some missingness in age, so not all participants are represented. Ancestry Definitions: AAC: African American/Caribbean, AFR: African, AJ: Ashkenazi Jewish, AMR: Latino and Indigenous Americas, CAS: Central Asian, EAS: East Asian, EUR: European, MDE: Middle Eastern, SAS: South Asian. Biobanks: GP2: Global Parkinson’s Genetics Program, AoU: All of Us, UKB: UK Biobank. NBA: NeuroBooster Array; WGS: Whole genome sequencing
