## Supplementary Figure 2 for "Association of *ITSN1* variants with Parkinson’s disease risk and onset in large-scale biobank data"

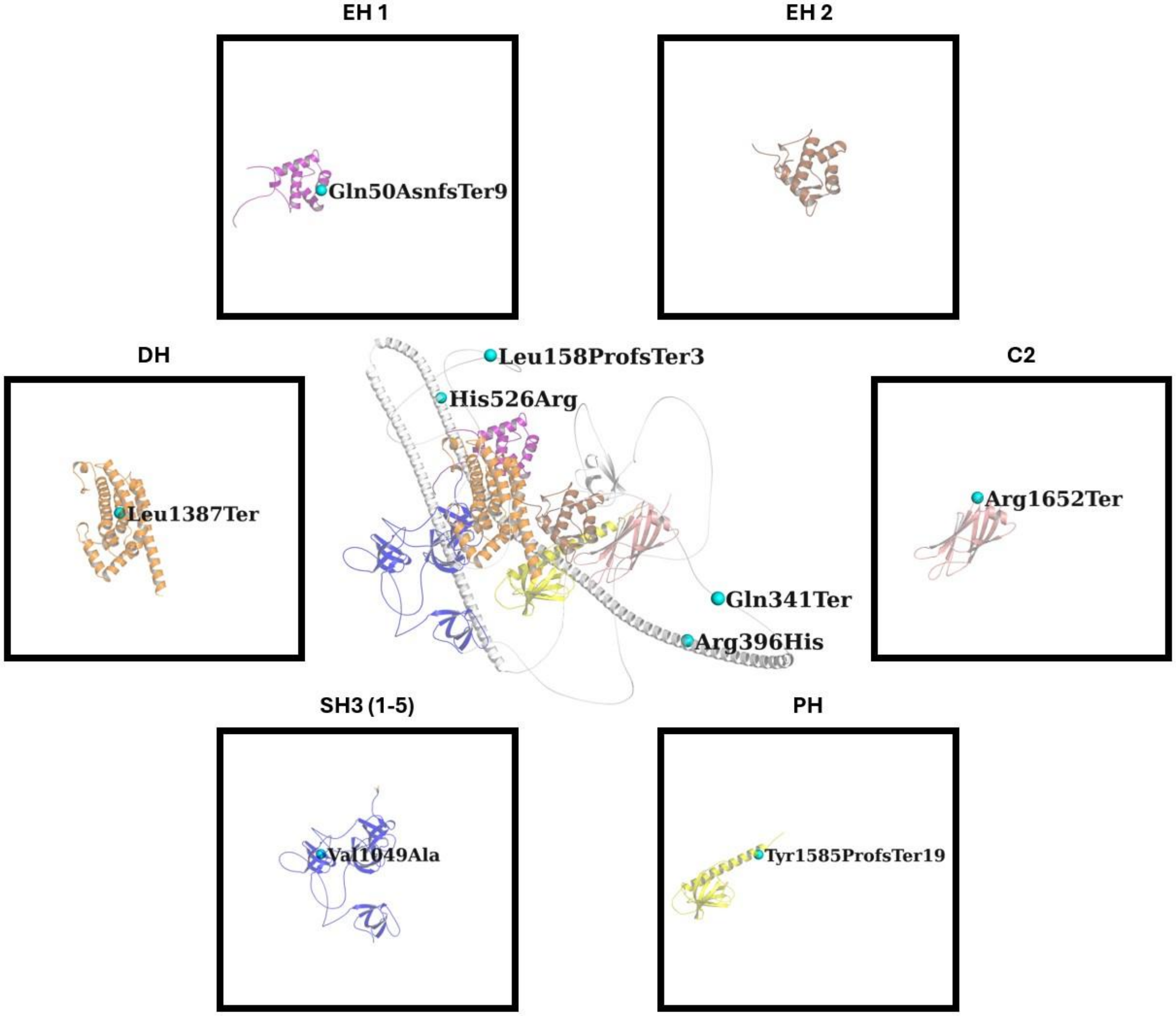



**Supplementary Figure 2 - Mutation sites from identified *ITSN1* genetic variants visualized on the AlphaFold3 predicted protein structure.** Five of the identified variants are found within annotated structural domains, color-coded as follows: EH-1 (purple), EH-2 (brown), SH3 1-5 (blue), DH (orange), PH (yellow), and C2 (light pink). The remaining four variants are found in non-domain regions and are indicated on the central protein structure.
